# NONLINEAR DYNAMICS OF HEART RATE VARIABILITY IN PATIENTS WITH PHARMACOLOGICALLY CONTROLLED HYPERTENSION

**DOI:** 10.64898/2026.12.14.26370459

**Authors:** Luis Benavides-Roca, Mauricio Flores-Quezada, Beatrice Cairo, Alberto Porta, Antonio Roberto Zamunér

## Abstract

**Objective:** To investigate nonlinear heart rate variability (HRV) dynamics in patients with pharmacologically treated hypertension at rest and during orthostatic stress, and to determine whether nonlinear indices provide complementary information beyond conventional linear measures.

**Methods:** This cross-sectional observational study analyzed 68 adults aged 30-60 years, including 37 healthy controls and 31 hypertensive patients receiving antihypertensive monotherapy. Heart period series were recorded during 10 minutes of supine rest and 10 minutes of active standing. Segments of 256 consecutive heart periods were analyzed using conventional linear indices, symbolic dynamics, and entropy-derived complexity indices. Group and posture effects were assessed using two-way repeated-measures analysis of variance.

**Results:** Hypertensive patients exhibited higher percentages of symbolic patterns with no variations (0V%) and lower percentages of patterns with two like variations (2LV%), suggesting greater sympathetic and reduced parasympathetic cardiac modulation. Both the complexity index (CI) and normalized complexity index (NCI) were lower in hypertensive patients. Significant group effects were observed for 0V%, 2LV%, CI, and NCI (all p < 0.05), independently of posture. No significant group-by-posture interactions were observed. Nonlinear indices revealed autonomic differences that were largely undetected by conventional linear measures.

**Conclusions:** Pharmacologically treated hypertensive patients exhibit residual alterations in cardiac autonomic modulation and reduced complexity of heart period dynamics. Nonlinear HRV analysis provides complementary information beyond conventional linear measures, highlighting its potential value in characterizing residual autonomic dysfunction despite antihypertensive treatment.

## INTRODUCTION

Hypertension is one of the most prevalent chronic conditions worldwide, affecting approximately 33% of the adult population and representing a major contributor to cardiovascular morbidity and mortality, particularly through ischemic heart disease and stroke (WHO, 2025; Di Cesare et al., 2024; Stark et al., 2025). Although advances in pharmacological treatment have substantially improved blood pressure control, treated individuals whit hypertension (HTs) continue to exhibit elevated cardiovascular morbidity and mortality (Lawlor et al., 2011; Park et al., 2021).

Autonomic nervous system dysfunction plays an important role in the pathophysiology of hypertension and is commonly assessed through heart rate variability (HRV) (Schroeder et al., 2003). Reduced magnitude of heart period (HP) changes have been associated with both the future development of hypertension in normotensive individuals (Hoshi et al., 2021) and impaired autonomic modulation in established HTs (He et al., 2024; Lucini et al., 2018). Whether autonomic dysregulation persists despite antihypertensive therapy remains clinically relevant, particularly given its established association with adverse cardiovascular outcomes.

However, most studies in hypertension have relied predominantly on conventional linear HRV metrics (Schroeder et al., 2003; Shah et al., 2023). This approach may incompletely characterize autonomic cardiovascular regulation, which emerges from complex nonlinear interactions among central autonomic networks, baroreflex mechanisms, vascular oscillations, and cardiac pacemaker dynamics (Signorini et al., 2001). In addition, Sehgal et al. (2025) reported improvements in conventional HRV indices following antihypertensive therapy. In this context, conventional linear HRV metrics may have limited sensitivity for detecting subtle autonomic differences between pharmacologically treated HTs and normotensive adults.

In contrast, nonlinear HRV analysis approaches, including symbolic dynamics ((Porta et al., 2015, 2020), and complexity-derived indices (Porta et al., 1998; Porta, Faes, et al., 2007), quantify signal irregularity, pattern organization, and adaptive complexity, thereby capturing physiological properties not accessible through traditional time and frequency domain measures (Porta, Tobaldini, et al., 2007). Consistent with this perspective, Koichubekov et al., (2018) demonstrated altered entropy and correlation dimension in HTs, supporting the notion that hypertension is associated with reduced complexity of autonomic regulation. These nonlinear approaches may be particularly informative during physiological perturbations that challenge autonomic reserve, such as orthostatic stress. Transition from supine to standing imposes rapid baroreflex-mediated adjustments in sympathetic and parasympathetic outflows, providing a functional test of cardiovascular adaptability. Previous work has shown that HTs exhibit altered HRV responses to orthostatic challenge (Lucini et al., 2014). Whether nonlinear HRV indices can detect subtle residual autonomic impairment in pharmacologically treated HTs, particularly under dynamic regulatory challenge, remains insufficiently explored.

Therefore, the aim of the present study was to assess nonlinear HRV dynamics in pharmacologically treated HTs at rest in supine position (REST) and during orthostatic stress induced by active standing (STAND), and to determine whether these indices provide additional discriminatory information beyond conventional linear HRV measures. We hypothesized that nonlinear indices would be more sensitive in detecting subtle differences between individuals with pharmacologically controlled hypertension and normotensive controls.

## METHODS

### Study design

This study is a cross-sectional observational study approved by the Ethics Committee of the institution (omitted for reviewing purposes, under protocol number 208).

### Participants

The study population consisted of 68 individuals aged between 30 and 60 years old. The sample included 48 healthy controls (HCs, 22 men and 26 women) and 34 HTs (16 men and 15 women). Participants were included if they had diagnosis confirmed by a certified cardiologist according to national guidelines for primary or essential hypertension in individuals aged 15 years or older (MINSAL, 2010). Additionally, participants were required to have been diagnosed with hypertension for at least one year and to be receiving continuous antihypertensive monotherapy. Individuals with any additional cardiovascular disease (such as atrial fibrillation, arrhythmias, or pacemaker use) or metabolic conditions such as diabetes mellitus, liver, kidney, or lung diseases were excluded.

### Procedures

Both groups followed the same procedure in the same laboratory environment with controlled conditions. During the evaluation, participants were informed about the characteristics of the study and the type of measurements to be performed. Inclusion criteria were verified, informed consent was obtained, and anthropometric measurements were taken using a calibrated scale (Seca 720, Hamburg, Germany).

The evaluation protocol required participants to attend the laboratory in the morning (8:00 am to 12:00 pm) without having consumed stimulants (chocolate, coffee, tea, etc.), and were advised to refrain from physical activity for at least 24 h and to eat at least one hour before the measurement.

All participants began with a blood pressure assessment, measured on the left arm using an automatic digital device (Omron HEM-907 sphygmomanometer, Healthcare, Tokyo, Japan). Measurements included systolic blood pressure (SBP) and diastolic blood pressure (DBP). Mean blood pressure (MAP) was computed as (2 × DBP + SBP) / 3). This evaluation was performed three times with a one-minute interval between measurements, and the average was used.

Subsequently, HRV was measured using a heart rate monitor (Polar V800, Polar Electro Co. Ltd., Finland) and a chest strap transmitter (Polar H10), positioned at the level of the fifth intercostal space (Giles et al., 2015). Participants remained for 10 minutes in a supine position (REST) and then 10 minutes in active orthostatism (STAND).

Participants were instructed to breathe spontaneously, remain still, and avoid speaking during recordings to minimize artifacts. Respiratory rate was visually monitored, ensuring values remained between 9 and 24 breaths per minute, keeping oscillations within the frequency range from 0.15 to 0.40 Hz.

After measurement, a segment of 256 consecutive HPs with the highest stability was selected for analysis (Catai et al., 2020; Task Force, 1996). Spectral analysis was performed using Kubios HRV software (version 3.3.1, Finland) via a non-parametric method based on the computation of the Fourier transform.

Spectral markers were obtained in the low frequency (LF: 0.04–0.15 Hz) and high frequency (HF: 0.15–0.40 Hz) bands and were expressed in absolute units. The LF/HF ratio was also calculated (Malik et al., 1996).

A symbolic analysis was performed to better estimate cardiac sympathetic modulation (Porta et al., 2001). Symbolization procedure is based on uniform quantization over 6 bins. After symbolization symbolic patterns of length 3 were built by concatenating consecutive symbols. The method provides four indices representing the percentage (%) of four families of pattens classified according to the sign and number of variations between consecutive symbols. The four classes are: i) 0V, featuring patterns with no variations; ii) 1V, featuring patterns with one variation; iii) 2LV, featuring patterns with two variations with the same sign; 2UV, featuring patterns with twovariations of opposite sign. Previous studies indicate that the percentage of 0V (0V%) is mainly under sympathetic control, while the percentage of 2LV (2LV%) and 2UV (2UV%) mainly reflect parasympathetic modulation. Conversely, the percentage of 1V (1V%) is linked to the activity of both sympathetic and vagal branches of the autonomic nervous system.

Complexity index (CI) was computed via corrected conditional entropy assessing the residual uncertainty associated to the most recent HP when previous values are known (Porta et al., 1998). Conditional entropy was estimated after symbolization of the series using uniform quantization using 6 bins like in the case of symbolic analysis. Correction was applied to prevent the bias versus regularity observed when exploring progressively longer patterns, thus optimizing the pattern length as the number of HPs reducing to the maximum extent future uncertainty (Porta et al 1998). Normalized CI (NCI) was obtained by dividing CI by the Shannon entropy of the series(Porta, Faes, et al., 2007).

### Statistical analysis

The statistical analysis was conducted using IBM SPSS Statistics for Windows, Version 22.0 (IBM Corp., New York, USA). The Kolmogorov–Smirnov test was used to assess normality.

Group comparisons were conducted using a two-way repeated measures ANOVA to evaluate the interaction between posture (i.e., REST vs STAND) and groups (i.e., HC vs HT) for blood pressure values and HRV markers. When a significant interaction was found, Bonferroni’s post hoc test was applied for pairwise comparisons.

## RESULTS

Tables 1 shows the demographic and clinical characteristics of the HC and HT participants.

Table 2 compares HT and HC groups. No significant differences were observed in the between group comparisons (p > 0.05). A significant effect of STAND was observed for almost all studied variables, except for the LF power and 1V% markers (p > 0.05), thus suggesting that regardless of the group, the cardiac autonomic control responded to the orthostatic challenge (p < 0.05). On the other hand, a significant main effect of group was found for 0V% (F_1, 66_ = 7.51, p = 0.01, η²p = 0.1), 2LV% (F_1, 66_ = 10.3, p < 0.001, η²p = 0.135), NCI (F_1, 66_ = 8.44, p < 0.001, η²p = 0.11) and CI (F_1, 66_ = 4.13, p < 0.001, ηp² = 0.059), thus suggesting that HTs presented higher cardiac sympathetic modulation, lower cardiac parasympathetic modulation and lower complexity of HP dynamics and this conclusion was valid regardless of posture. In addition, nonlinear indices were more suitable for capturing subtle differences between groups than linear indices.

**Table 1.** Demographic characteristics of the HC and HT participants.

| **variable** | HCs (n = 37) | HTs (n = 31) | p-value |
|---|---|---|---|
| age (years) | 41.2 ± 6.8 | 44.6 ± 7.8 | 0.06 |
| male/female (n) | 19/18 | 18/13 | - |
| body mass index (kg/m<sup>2</sup>) | 28.2 ± 4.2 | 29.8 ± 6.4 | 0.24 |
| systolic blood pressure | 117 ± 10 | 128 ± 13.4 | < 0.001 |
| diastolic blood pressure | 77.9 ± 8.0 | 85.9 ± 10.8 | < 0.001 |
| **Medication use (n/%)** |  |  |  |
| angiotensin receptor blockers | - | 19 / 61.3% | - |
| beta blockers | - | 3 / 9.7% | - |
| angiotensin-converting enzyme | - | 5 / 16.3% | - |
| calcium channel blockers | - | 2 / 6.4% | - |
| diuretics | - | 2 / 6.4% | - |

**Table 2.** Comparation of parameters of HRV between HCs and HTs.

| **Variable** | HCs (n = 37) |  | HTs (n = 31) |  | p-value |  |  |
| **Linear índices** | REST | STAND | REST | STAND | posture | group | interactions |
|---|---|---|---|---|---|---|---|
| Mean (ms) | 945 ± 153 | 788 ± 121 | 875 ± 143 | 749 ± 124 | <0.001 | 0.09 | 0.1 |
| Variance (ms<sup>2</sup>) | 1810 ± 1580 | 1585 ± 1420 | 1340 ± 1540 | 1010 ± 850 | 0.03 | 0.08 | 0.58 |
| LF (ms<sup>2</sup>) | 531 ± 501 | 689 ± 694 | 329 ± 341 | 378 ± 344 | 0.13 | 0.01 | 0.427 |
| HF (ms<sup>2</sup>) | 603 ± 780 | 223 ± 316 | 343 ± 585 | 95.6 ± 99.2 | <0.001 | 0.23 | 0.28 |
| LF/HF | 1.44 ± 1.28 | 5.38 ± 3.43 | 2.39 ± 3.40 | 4.79 ± 3.96 | <0.001 | 0.74 | 0.16 |
| **Non linear índices** |  |  |  |  |  |  |  |
| 0V% (%) | 19.8 ± 13.5 | 33.9 ± 11.8 | 28.6 ± 15.2 | 39.4 ± 12.8 | <0.001 | 0.01 | 0.39 |
| 1V% (%) | 47.5 ± 5.12 | 48.5 ± 5.35 | 45.7 ± 5.74 | 46.1 ± 8.20 | 0.45 | 0.09 | 0.75 |
| 2LV% (%) | 12.2 ± 7.94 | 8.71 ± 5.48 | 8.28 ± 6.25 | 5.74 ± 3.27 | 0.004 | 0.002 | 0.63 |
| 2UV% (%) | 20.2 ± 9.44 | 8.92 ± 5.69 | 17.4 ± 8.18 | 8.80 ± 4.81 | <0.001 | 0.29 | 0.24 |
| NCI | 0.744 ± 0.08 | 0.629 ± 0.08 | 0.68 ± 0.11 | 0.59 ± 0.09 | <0.001 | 0.01 | 0.32 |
| CI | 1.03 ± 0.17 | 0.929 ± 0.15 | 0.97 ± 0.20 | 0.85 ± 0.16 | 0.04 | <0.001 | 0.7 |

*HC: healthy control; HT: hypertensive subject; REST: at rest in supine position; STAND: active standing; LF: low frequency power expressed in absolute units; HF: High frequency power expressed in absolute units; LF/HF: ratio of the LF to HF; 0V%: percentage of patterns with no variation; 1V%: percentage of patterns with 1 variation, 2LV%: percentage of patterns with two like variations, 2UV%: percentage of patterns with two unlike variations, NCI: normalized complexity index, CI: complexity index expressed in nats. The symbol \* indicates p<0.05 standing vs supine; the symbol # indicates p<0.05 hypertensive vs controls.*

## Discussion

The main findings of the present study are that traditional linear HRV indices have limited ability to discriminate between HCs and pharmacologically treated HTs. In contrast, nonlinear analysis, particularly the symbolic indices like 0V% and 2LV% and the complexity measures like NCI and CI, demonstrated greater discriminatory capacity between groups. These findings suggest that alterations in cardiovascular autonomic regulation associated with hypertension are more effectively characterized by nonlinear approaches. Furthermore, HTs exhibited lower complexity indices, indicating reduced complexity and adaptability of cardiovascular regulation compared with healthy controls. This reduction was accompanied by higher blood pressure levels in the HT group.

To our knowledge, no previous study has been specifically designed to compare the discriminatory performance of linear and nonlinear HRV indices between healthy individuals and pharmacologically treated HTs. Previous studies have consistently reported autonomic dysfunction in hypertension, characterized by reduced vagal modulation, increased sympathetic influence, and greater rigidity of cardiovascular regulation (Jae et al., 2016; Hoshi et al., 2021). However, the present findings indicate that these autonomic alterations are not equally detected by all HRV approaches, particularly in individuals receiving antihypertensive treatment.

One possible explanation for the superior discriminatory performance of nonlinear indices is that cardiovascular regulation emerges from the interaction of neural, humoral, vascular, and mechanical control mechanisms operating across multiple temporal scales. These interactions generate complex dynamics that cannot be fully described by measures based solely on the magnitude of HP fluctuations. Accordingly, nonlinear methods quantify structural and dynamical properties of the cardiac rhythm, such as complexity, regularity, and pattern organization, providing complementary information beyond conventional time- and frequency-domain analyses (Perkiömäki et al., 2005 ; Shaffer & Ginsberg, 2017). In this context, previous studies have shown that hypertension is accompanied by a progressive loss of complexity, with heart rhythm becoming more regular and predictable, reduced entropy, and attenuation of the chaotic dynamics that characterize healthy cardiovascular regulation (Koichubekov et al., 2018). Similarly, HTs exhibit greater recurrence of cardiac patterns, indicating a less adaptable cardiovascular system even under pharmacological treatment (Rojas-Vite et al., 2021). This interpretation is supported by evidence showing that pathological conditions are characterized by progressive loss of complexity, increased regularity, and reduced adaptability of cardiovascular dynamics (Huikuri et al., 2009; Barysenka et al., 2020), which is consistent with the lower NCI and CI values observed in the HT group.

An important aspect of the present study is that all HT participants were receiving stable antihypertensive monotherapy. Therefore, the observed autonomic alterations cannot simply be attributed to uncontrolled blood pressure. Instead, they suggest that residual impairment of cardiovascular autonomic regulation may persist despite pharmacological treatment. This observation may explain why nonlinear indices remained capable of distinguishing HTs from healthy controls even when conventional linear HRV measures showed limited discriminatory capacity. Previous studies reporting alterations in conventional HRV indices, such as LF and HF power (Prakash et al., 2005), frequently included untreated patients or individuals with more advanced autonomic impairment, which may partially explain the discrepancies with the present findings.

The autonomic alterations observed in HTs may be mediated by reduced baroreflex sensitivity, characterized by diminished vagal modulation and increased sympathetic activity directed toward the heart and peripheral vasculature, thereby limiting the capacity of the cardiovascular system to adapt efficiently to physiological stimuli such as postural change (Yugar et al., 2023). In addition, arterial stiffness, a common feature of hypertension, may impair mechanical transduction to arterial baroreceptors, further compromising autonomic regulation (Ooi et al., 2024). These mechanisms are further amplified by activation of neurohormonal pathways, particularly the renin–angiotensin–aldosterone system, which promotes sympathetic activation while suppressing vagal influence. Together, these mechanisms provide a plausible physiological basis for the reduced complexity and altered symbolic dynamics observed in the HT group.

From a clinical perspective, alterations in the nonlinear dynamics of cardiac autonomic control have been associated with an increased risk of mortality in other clinical populations (Stein et al., 2005; Suzuki et al., 2012). Therefore, the alterations observed in individuals with HT despite pharmacological treatment may have important clinical implications. Although the prognostic relevance of these findings remains to be established, our results highlight the potential value of incorporating nonlinear measures of cardiac autonomic control into cardiovascular assessment. Future longitudinal studies are warranted to investigate whether these alterations are associated with an increased risk of adverse cardiovascular events and mortality in this population.

### Study Limitations

Although all HTs were receiving stable antihypertensive monotherapy, different antihypertensive drug classes may exert distinct effects on autonomic cardiovascular regulation. Because most participants were treated with angiotensin receptor blockers, whereas the remaining drug classes were represented by only a few individuals, subgroup analyses according to medication class were not feasible. Consequently, the observed autonomic alterations cannot be completely separated from the potential influence of specific pharmacological therapies. Future studies including larger samples within each antihypertensive drug class are warranted to clarify the influence of different pharmacological therapies on cardiovascular autonomic regulation and to determine whether specific drug classes are associated with greater preservation or improvement of autonomic function.

## Conclusion

Pharmacologically treated HT adults exhibited alterations in cardiac autonomic regulation characterized by lower parasympathetic modulation, higher sympathetic predominance, and reduced complexity of heart rate dynamics compared with HCs. Nonlinear HRV indices demonstrated greater sensitivity for discriminating HT individuals than conventional linear measures. These findings suggest that nonlinear analyses may provide complementary information regarding residual autonomic dysfunction in treated hypertension.

## Data Availability

All data produced in the present study are available upon reasonable request to the authors

## Notes

### Competing Interest Statement

The authors have declared no competing interest.

### Author Declarations

The research project underlying our manuscript was reviewed and approved by the Scientific Ethics Committee (Comité de Ética Científica) of the Universidad Católica del Maule (CEC-UCM), Talca, Chile. Ethical approval was formally granted on December 26, 2022, under Approval Act No. 248/2022. Informed consent was obtained from all participants.

